# Aperiodic neural activity predicts the effect of dopaminergic medication on Parkinson’s disease symptom laterality

**DOI:** 10.64898/2026.12.14.26370410

**Authors:** Lorenzo Gaetano Amato, Marianna Angiolelli, Enrica Gallo, Mario de Luca, Gabriele Casagrande, Matteo Demuru, Damien Depannemaecker, Emahnuel Troisi Lopez, Alberto Mazzoni, Pierpaolo Sorrentino

## Abstract

Motor-symptom laterality is a defining clinical feature of Parkinson’s disease, yet its neurophysiological basis and its reconfiguration by dopaminergic treatment remain poorly characterized. Here we quantify intra- and interhemispheric imbalances in the aperiodic components of resting-state MEG recordings, acquired from 20 patients with Parkinson’s disease under both ON and OFF dopaminergic medication. The directional propagation bias of aperiodic neural activity was measured as the asymmetric component of Avalanche Transition Matrices (ATMs). We show that intrahemispheric ATM propagation asymmetry across subcortical and cortical connections correlates with contralateral symptom intensity (ρ = 0.75, p < 0.0001), while interhemispheric asymmetry correlates with symptom laterality (i.e., right–left symptom imbalance: ρ = 0.62, p < 0.0001). Moreover, medication-induced changes in ATM asymmetry between left occipital and right frontal regions predicted how medication impacted symptom laterality with 88% accuracy. These results demonstrate that ATM asymmetry encodes individual-level predictive information about symptom lateralization and dopaminergic treatment response.

## Introduction

Parkinson’s disease (PD) is one of the fastest-growing neurodegenerative disorders worldwide, whose affected population is expected to more than double by 2050^1^. Beyond the profound personal burden on patients and caregivers, PD imposes enormous socioeconomic costs, estimated at tens of billions of dollars annually in direct medical expenses, lost productivity, and long-term care^2^. The disease is characterized by a wide spectrum of motor and non-motor symptoms^3^. Motor manifestations^4^ (including resting tremor^5^, bradykinesia^6^, rigidity^7^, and postural instability^8^) arise from the progressive degeneration of dopaminergic neurons in the substantia nigra pars compacta^9^ (SNc), leading to striatal dopamine depletion and altered basal ganglia-thalamo-cortical circuit dynamics^10–12^. Despite significant advances in symptomatic treatment, no definitive intervention currently exists that is capable of tackling all symptoms at once^13–15^. A key challenge to progress is the lack of reliable, objective neural markers to track disease progression, stratify patients, and predict individual responses to treatment^16^. Identifying such biomarkers, especially those derivable from non-invasive neurophysiological recordings, represents a major priority in translational neuroscience.

Motor symptom asymmetry is a characteristic clinical feature of PD and has traditionally been linked to an uneven distribution of subcortical pathology^17^. Neuropathological, magnetic resonance spectroscopy, metabolic, and dopaminergic imaging studies have consistently identified asymmetries within the nigrostriatal system^18–22^. Across these modalities, the nigrostriatal pathway contralateral to the more affected body side generally carries a greater pathological burden^23^, including more pronounced nigral and putaminal damage and weaker dopaminergic function^23^. This asymmetric organization is not confined to subcortical nuclei: differences in resting and movement-related activity have also been observed between the cortical hemispheres contralateral and ipsilateral to the more affected body side^24^. Task-based fMRI in drug-naïve patients revealed reduced lateralization during unilateral movement, potentially reflecting disrupted corticostriatal organization and compensatory recruitment of the ipsilateral hemisphere^25^. Electrophysiological studies further suggest that cortical lateralization can track individual differences in symptom expression: movement-related beta asymmetry measured with MEG covaried with clinical symptom asymmetry^26^, while EEG revealed altered frontal theta and beta lateralization, with beta lateralization associated with clinical disability^27^. Resting-state fMRI demonstrated striatal functional connectivity profiles that differed between left- and right-onset PD and were related to contralateral motor severity^28^, whereas cortical thickness analyses identified thinning of motor-related areas contralateral to the symptomatic side in left-onset, but not right-onset, PD^29^. Finally, postmortem prefrontal neurons exhibited hemispheric epigenetic, transcriptomic, and proteomic differences aligned with symptom lateralization^30^. Taken together, these findings indicate that symptom laterality is embedded in brain organization across multiple spatial and biological scales. However, it remains unclear how this asymmetric pathological burden is expressed in spontaneous large-scale neural dynamics and whether its reorganization under dopaminergic treatment parallels side-specific changes in motor symptoms^31^.

While neural activity has usually been investigated in terms of oscillatory activity^32^, previous evidence on the link between medication intake and neural activity in PD suggests this aspect can be investigated with complementary approaches that are not restricted to a predefined frequency band^33–35^. Neuronal avalanches^36^ are transient, aperiodic cascades of suprathreshold activity that recruit distributed neural populations across multiple spatial and temporal scales. Rather than quantifying how strongly a region oscillates within a given band, avalanche analysis characterizes when spontaneous activity events occur and how they spread through the brain. Avalanche Transition Matrices^37^ (ATMs) describe this propagation by estimating the probability that activation at one recording site is followed by activation at another during an avalanche. They therefore provide a structured representation of the preferred routes and temporal organization of large-scale activity, complementing spectral power and conventional functional-connectivity measures. ATM-derived propagation patterns have revealed disease-related alterations in mild cognitive impairment^38^, while other avalanche-derived measures have been associated with disease severity in amyotrophic lateral sclerosis^39,40^.

Preliminary evidence supports the relevance of this framework in PD. Using simultaneous bilateral recordings from the subthalamic nucleus (STN) and motor cortex, Agouram et al.^33^ found that the OFF-medication state was characterized by more frequent but shorter and smaller avalanches, whereas levodopa produced fewer, longer and more spatially extended events. Building upon this evidence, ATMs derived from resting-state MEG recordings have recently been employed to develop the *Virtual Parkinsonian Patient* framework^41^, a whole-brain computational model explicitly capturing empirical dopamine dynamics in PD. Despite these advancements, it remains unknown whether ATMs relate to lateralized changes in motor symptoms and whether medication reorganizes the direction of avalanche propagation between hemispheres.

We hypothesized that clinical symptom laterality is reflected by imbalances in neural propagation, which can be estimated by ATM asymmetry, quantifying the directionality of activity propagation for each pair of regions. This asymmetry can occur between regions across the two hemispheres, quantifying the interhemispheric directional bias in propagation of aperiodic neural activity. We predicted that directional ATM asymmetry at rest would be associated with the clinical laterality of akinetic-rigid symptoms. According to this hypothesis, medication-induced changes in propagation biases would track corresponding changes in clinical laterality.

We computed ATMs from resting-state MEG recordings from 20 patients with Parkinson’s disease (Figure 1a), with the aim of characterizing interhemispheric asymmetry in avalanche propagation and linking it to the laterality of motor symptoms. Recordings and clinical assessments were available under both OFF and ON dopaminergic medication conditions, enabling a within-subject investigation of how pharmacological treatment modifies the interhemispheric structure of neural dynamics. We first assessed how ATM asymmetry was affected by medication intake, also estimating the relationship of medication-induced changes in global ATM asymmetry with symptom laterality (measured as the difference between right and left akinetic symptoms, see Methods). Then, we assessed the correlation between region-specific ATM asymmetry values (Figure 1b) and symptom laterality. We specifically examined whether the asymmetry of ATMs, as measured at rest, could predict the lateralization of akinetic-rigid symptoms, and whether medication-induced changes in ATM asymmetry predict the lateralized effects of treatment on motor signs (Figure 1c). Our findings highlight that resting-state ATM asymmetry, captured entirely without task demands from resting-state recordings, is sufficient to predict how dopaminergic therapy will shift the balance of motor symptoms across the two body sides. These results suggest that the interhemispheric organization of spontaneous neural avalanches carries clinically relevant information about individual PD patients that is invisible to hemisphere-averaged analyses, and that ATMs offer a principled framework for incorporating laterality into the neural characterization of the disease.

**Figure 1.**
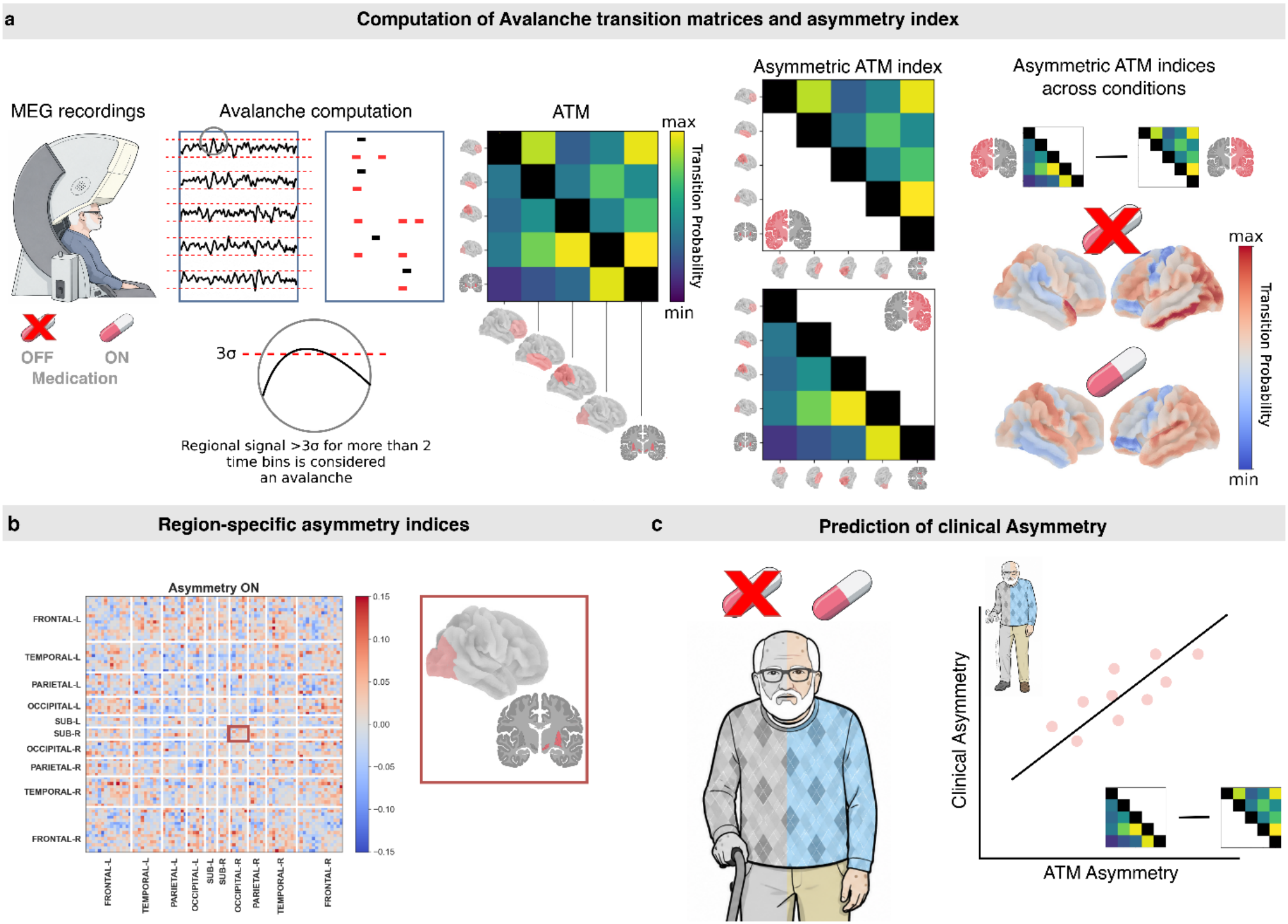
Analysis pipeline overview. Schematic representation of the full analytical workflow. **(a)** Resting-state MEG signals were recorded from PD patients under both ON and OFF dopaminergic medication conditions and used to extract neuronal avalanches (using a threshold of 3σ, with σ the standard deviation of regional neural activity). Avalanches were later used to derive Avalanche Transition Matrices (ATMs). The antisymmetric component of each ATM was extracted to isolate directional asymmetries in avalanche propagation, which were then analyzed across medication conditions. **(b)** Regional asymmetry indices were then computed by aggregating connection-level asymmetries across predefined lobar and subcortical regions. **(c)** These indices were subsequently used to predict the laterality of motor symptoms and to characterize medication-induced changes in interhemispheric balance.

## Results

### Clinical characterization of motor symptoms under ON and OFF conditions

The cohort comprised 20 patients with Parkinson’s disease, including 14 men (70%) and 6 women (30%). Mean age was 64.5 ± 12.2 years (full range: [40, 81] years), and mean educational attainment was 11.0 ± 3.9 years. The median Hoehn and Yahr stage was 2 (full range: [1, 4]).

Motor symptom severity was assessed in all 20 patients under both ON and OFF dopaminergic medication conditions using a battery of lateralized clinical measures. Akinesia was quantified separately for the right and left body sides by summing individual motor sub-scores covering rigidity, finger tapping, hand movements, pronation-supination, foot tapping, and leg agility (full item-level values are reported in Supplementary Tables 1 and 2). Composite scores were used to increase the dynamic range of the measures and support subsequent correlation analyses, given that individual items are scored on a 0–4 scale. Tremor symptoms were similarly aggregated for each side from kinetic hand tremor and resting tremor amplitude scores for the arm and leg. The total UPDRS-III score was significantly higher in the OFF condition relative to ON (OFF: 29.1 ± 15.5; ON: 17.8 ± 9.8; paired t-test: t = 5.3, p = 0.00004), confirming the expected overall efficacy of dopaminergic treatment. Composite right-body akinesia was significantly reduced under ON medication (ON: 5.2 ± 3.6; OFF: 9.0 ± 5.9; paired t-test: t = 4.3, p = 0.0003), as was left-body akinesia (ON: 5.9 ± 3.0; OFF: 9.6 ± 4.9; paired t-test: t = 5.1, p = 0.00006). Overall laterality (defined as the right-left difference in the akinesia score, see Methods) was relatively untouched by medication, showing similar values in the ON condition (−0.7 ± 2.1, negative sign indicating left laterality) and in the OFF condition (−0.6 ± 3.8), with no relevant differences across conditions (paired t-test: t = 0.17, p = 0.87).

Tremor scores, by contrast, did not differ significantly between conditions on either side (right tremor: ON: 0.050 ± 0.22, OFF: 0.20 ± 0.52, *p* = 0.30; left tremor: ON: 0.10 ± 0.45, OFF: 0.10 ± 0.45, *p* = 0.99). Given the absence of a medication effect on tremor, subsequent analyses of the relationship between ATM asymmetry and clinical laterality focused exclusively on akinesia scores.

### ATM asymmetry structure and its prevalence across patients

For each of the 20 patients, we computed ATM asymmetry matrices under both ON and OFF dopaminergic medication conditions (Figure 2). To assess whether individual patients exhibited a systematic directional bias in interhemispheric avalanche propagation rather than a balanced distribution of left-to-right and right-to-left asymmetries, we tested whether the median of each patient’s asymmetry matrix differed significantly from zero (Wilcoxon signed-rank test) and then assessed the prevalence of lateralized patients in each medication condition with a binomial test, reporting individual results (Figure 2a). Under the ON condition, the number of patients showing relevant ATM lateralization was significant (16/20 patients, two-tailed binomial test, p = 0.012), while it was not significant in the OFF condition (12/20 patients, two-tailed binomial test, p = 0.50). At the individual level, 11 patients exhibited significant ATM lateralization in both conditions, while 1 showed ATM lateralization only in the OFF condition and 5 exclusively in the ON condition.

**Figure 2.**
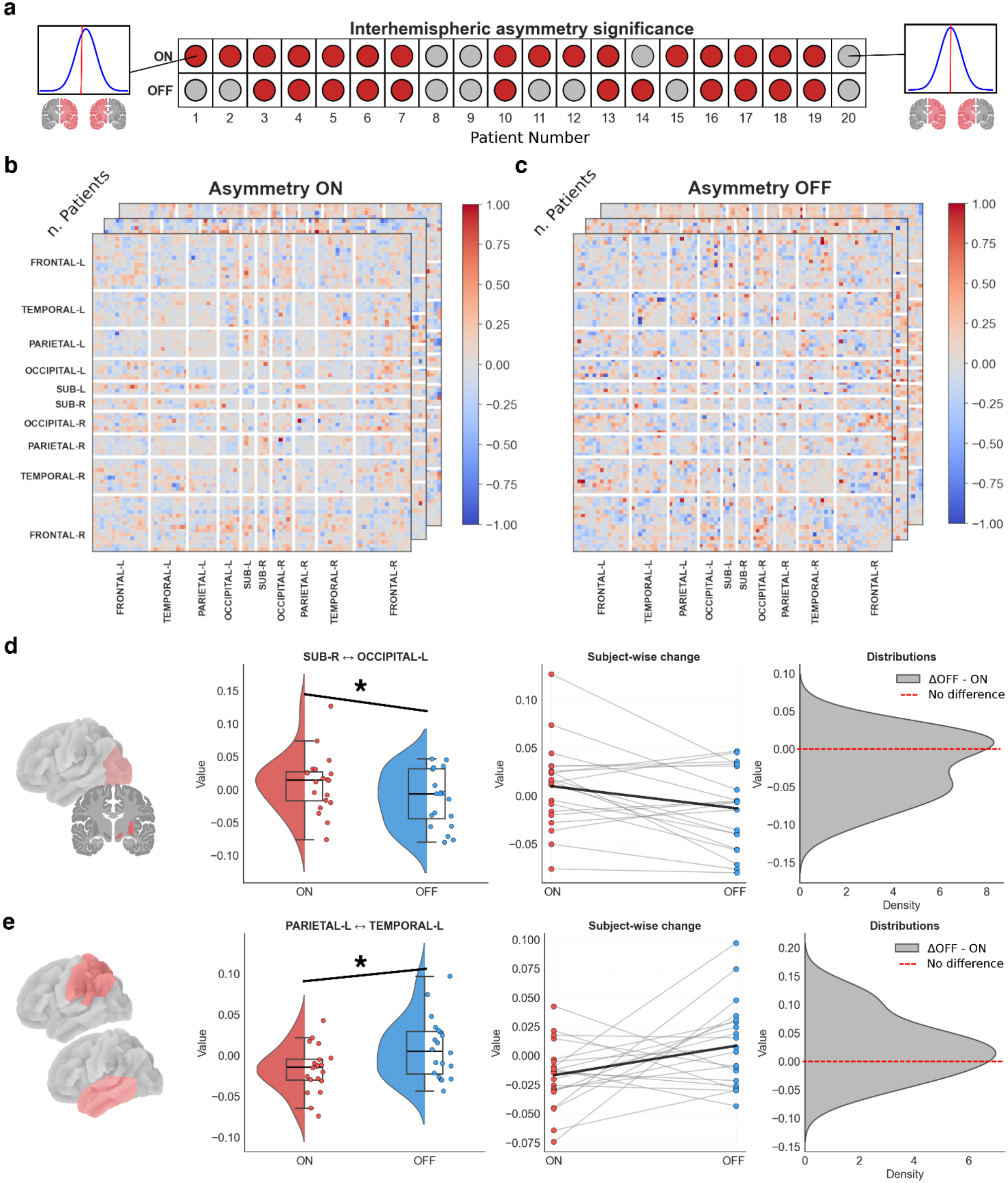
ATM asymmetry under ON and OFF medication conditions. **(a)** Participants with significant asymmetry lateralization in ON and OFF conditions. Red dots represent patients with significant lateralization, i.e., with an ATM asymmetry matrix whose median is significantly non-zero (see inset), while grey dots represent patients with no relevant lateralization. **(b–c)** Group-average ATM asymmetry matrices computed for the ON (b) and OFF (c) medication conditions, with brain regions grouped according to their macro-area of pertinence. **(d–e)** Boxplots of regional asymmetry indices for the regions showing significant paired differences between medication conditions at the group level, with individual patient values overlaid as single dots. Distributions of ON–OFF differences for the same regions are also reported with the zero-difference line highlighted.

### Group-level regional asymmetry differences between ON and OFF conditions

We then examined whether the asymmetry of regional-level connections, aggregated across pairs of lobar and subcortical areas, differed systematically between ON and OFF conditions at the group level (Figure 2b–c). An initial analysis based on paired t-tests between medication conditions identified two region-pair connections showing nominally significant ON–OFF differences (Figure 2d–e): the left temporal–left parietal connection (ON: 0.017 ± 0.028; OFF: −0.0084 ± 0.036; paired t-test: *p* = 0.042) and the left occipital–right subcortical connection (ON: −0.0098 ± 0.043; OFF: 0.013 ± 0.041; paired t-test: *p* = 0.021). Neither result survived correction for multiple comparisons, indicating that these effects, while directionally consistent, require further validation, possibly with a larger sample size. Complete results are reported in Table 1.

**Table 1.** Regional asymmetry values of ATMs. Standard deviation values are reported in brackets. P-values refer to the paired t-test between ON and OFF conditions, with nominally significant differences (uncorrected p < 0.05) highlighted in bold.

| **Connection** | **ON mean (SD)** | **OFF mean (SD)** | **p-val** | **Connection** | **ON mean (SD)** | **OFF mean (SD)** | **p-val** |
|---|---|---|---|---|---|---|---|
| FRONTAL-L ↔ FRONTAL-L | 0.0033 (0.0239) | 0.0091 (0.0358) | 0.55 | TEMPORAL-R ↔ PARIETAL-L | 0.0039 (0.0340) | -0.0012 (0.0386) | 0.93 |
| FRONTAL-L ↔ FRONTAL-R | 0.0094 (0.0214) | 0.0147 (0.0209) | 0.49 | TEMPORAL-R ↔ PARIETAL-R | -0.0038 (0.0366) | -0.0076 (0.0297) | 0.76 |
| FRONTAL-L ↔ TEMPORAL-L | -0.0051 (0.0286) | -0.0116 (0.0303) | 0.53 | TEMPORAL-R ↔ OCCIPITAL-L | 0.0004 (0.0287) | 0.0016 (0.0321) | 0.90 |
| FRONTAL-L ↔ TEMPORAL-R | -0.0123 (0.0443) | -0.0162 (0.0404) | 0.75 | TEMPORAL-R ↔ OCCIPITAL-R | -0.0002 (0.0345) | 0.0033 (0.0186) | 0.63 |
| FRONTAL-L ↔ PARIETAL-L | -0.0076 (0.0468) | -0.0047 (0.0399) | 0.83 | TEMPORAL-R ↔ SUB-L | 0.0041 (0.0381) | 0.0074 (0.0328) | 0.80 |
| FRONTAL-L ↔ PARIETAL-R | -0.0116 (0.0475) | 0.0033 (0.0328) | 0.23 | TEMPORAL-R ↔ SUB-R | 0.0044 (0.0309) | 0.0091 (0.0266) | 0.59 |
| FRONTAL-L ↔ OCCIPITAL-L | -0.0181 (0.0454) | -0.0212 (0.0523) | 0.86 | PARIETAL-L ↔ PARIETAL-L | 0.0047 (0.0312) | 0.0157 (0.0405) | 0.44 |
| FRONTAL-L ↔ OCCIPITAL-R | -0.0063 (0.0397) | -0.0319 (0.0473) | 0.14 | PARIETAL-L ↔ PARIETAL-R | -0.0009 (0.0274) | 0.0030 (0.0276) | 0.70 |
| FRONTAL-L ↔ SUB-L | 0.0013 (0.0425) | -0.0240 (0.0363) | 0.099 | PARIETAL-L ↔ OCCIPITAL-L | 0.0206 (0.0610) | 0.0110 (0.0449) | 0.59 |
| FRONTAL-L ↔ SUB-R | -0.0125 (0.0468) | -0.0096 (0.0444) | 0.83 | PARIETAL-L ↔ OCCIPITAL-R | 0.0188 (0.0602) | 0.0219 (0.0551) | 0.83 |
| FRONTAL-R ↔ FRONTAL-R | 0.0094 (0.0321) | 0.0130 (0.0300) | 1.0 | PARIETAL-L ↔ SUB-L | -0.0008 (0.0472) | -0.0167 (0.0411) | 0.24 |
| FRONTAL-R ↔ TEMPORAL-L | -0.0050 (0.0302) | -0.0045 (0.0247) | 0.96 | PARIETAL-L ↔ SUB-R | 0.0007 (0.0660) | -0.0040 (0.0453) | 0.60 |
| FRONTAL-R ↔ TEMPORAL-R | -0.0135 (0.0413) | -0.0173 (0.0442) | 0.76 | PARIETAL-R ↔ PARIETAL-R | -0.0020 (0.0378) | -0.0095 (0.0304) | 0.52 |
| FRONTAL-R ↔ PARIETAL-L | -0.0033 (0.0588) | -0.0041 (0.0425) | 0.96 | PARIETAL-R ↔ OCCIPITAL-L | 0.0251 (0.0587) | 0.0285 (0.0556) | 0.84 |
| FRONTAL-R ↔ PARIETAL-R | -0.0069 (0.0358) | 0.0050 (0.0374) | 0.16 | PARIETAL-R ↔ OCCIPITAL-R | 0.0117 (0.0462) | 0.0311 (0.0661) | 0.28 |
| FRONTAL-R ↔ OCCIPITAL-L | -0.0195 (0.0475) | -0.0361 (0.0516) | 0.35 | PARIETAL-R ↔ SUB-L | -0.0020 (0.0499) | -0.0203 (0.0512) | 0.36 |
| FRONTAL-R ↔ OCCIPITAL-R | -0.0134 (0.0425) | -0.0311 (0.0500) | 0.27 | PARIETAL-R ↔ SUB-R | -0.0201 (0.0433) | -0.0166 (0.0399) | 0.80 |
| FRONTAL-R ↔ SUB-L | 0.0051 (0.0467) | -0.0178 (0.0408) | 0.17 | OCCIPITAL-L ↔ OCCIPITAL-L | -0.0047 (0.0254) | 0.0130 (0.0502) | 0.21 |
| FRONTAL-R ↔ SUB-R | -0.0193 (0.0528) | -0.0135 (0.0568) | 0.75 | OCCIPITAL-L ↔ OCCIPITAL-R | -0.0019 (0.0255) | 0.0067 (0.0284) | 0.27 |
| TEMPORAL-L ↔ TEMPORAL-L | 0.0077 (0.0293) | 0.0036 (0.0284) | 0.69 | OCCIPITAL-L ↔ SUB-L | 0.0166 (0.0473) | 0.0006 (0.0499) | 0.27 |
| TEMPORAL-L ↔ TEMPORAL-R | 0.0010 (0.0292) | 0.0007 (0.0158) | 0.97 | **OCCIPITAL-L ↔ SUB-R** | **-0.0098 (0.0432)** | **0.0133 (0.0410)** | **0.021** |
| **TEMPORAL-L ↔ PARIETAL-L** | **0.0170 (0.0277)** | **-0.0084 (0.0360)** | **0.042** | OCCIPITAL-R ↔ OCCIPITAL-R | 0.0026 (0.0366) | 0.0072 (0.0289) | 0.67 |
| TEMPORAL-L ↔ PARIETAL-R | 0.0051 (0.0366) | -0.0002 (0.0220) | 0.62 | OCCIPITAL-R ↔ SUB-L | 0.0204 (0.0445) | 0.0023 (0.0556) | 0.28 |
| TEMPORAL-L ↔ OCCIPITAL-L | 0.0120 (0.0341) | 0.0148 (0.0458) | 0.80 | OCCIPITAL-R ↔ SUB-R | -0.0045 (0.0435) | 0.0175 (0.0536) | 0.14 |
| TEMPORAL-L ↔ OCCIPITAL-R | 0.0079 (0.0321) | 0.0191 (0.0387) | 0.35 | SUB-L ↔ SUB-L | -0.0012 (0.0454) | 0.0140 (0.0626) | 0.35 |
| TEMPORAL-L ↔ SUB-L | 0.0142 (0.0292) | -0.0008 (0.0343) | 0.20 | SUB-L ↔ SUB-R | -0.0049 (0.0365) | -0.0122 (0.0543) | 0.61 |
| TEMPORAL-L ↔ SUB-R | 0.0124 (0.0394) | 0.0056 (0.0416) | 0.64 | SUB-R ↔ SUB-R | 0.0120 (0.0386) | 0.0106 (0.0419) | 0.91 |
| TEMPORAL-R ↔ TEMPORAL-R | 0.0030 (0.0274) | -0.0072 (0.0416) | 0.93 |  |  |  |  |

### Connection-level analysis reveals topographic medication effects on neural activity propagation

To characterize medication-related changes with greater anatomical specificity, connection-level testing was performed on the individual edges spanning the regions identified in the regional analysis, using nonparametric Mann–Whitney tests and permutation tests with FDR correction (Figure 3). Five distinct connections showed consistent significant ON–OFF differences surviving FDR correction (Figure 3b–c). The right subcortical–left occipital connection exhibited a sign reversal across conditions, with negative asymmetry under ON and positive asymmetry under OFF (ON: −0.0098 ± 0.026; OFF: 0.013 ± 0.031; Mann–Whitney p = 0.0078; Cohen’s *d* = −0.80; *p*_FDR_ < 0.05). The left subcortical–left frontal connection showed increased asymmetry under ON relative to OFF (ON: 0.0013 ± 0.031; OFF: −0.024 ± 0.039; Mann–Whitney *p* = 0.0004; Cohen’s *d* = 0.71; *p*_FDR_ < 0.01), as did the left subcortical–right frontal connection (ON: 0.0051 ± 0.037; OFF: −0.018 ± 0.049; Mann–Whitney *p* = 0.0036; Cohen’s *d* = 0.53; *p*_FDR_ < 0.01) and the right occipital–left frontal connection (ON: −0.006 ± 0.044; OFF: −0.032 ± 0.044; Mann–Whitney *p* = 0.0002; Cohen’s *d* = 0.58; *p*_FDR_ < 0.05). Finally, the left parietal–left temporal connection also differed significantly between conditions (ON: 0.017 ± 0.045; OFF: −0.0084 ± 0.046; Mann–Whitney *p* = 0.0002; Cohen’s *d* = 0.56; *p*_FDR_ < 0.001). Together, these results indicate that dopaminergic medication systematically reconfigures the directionality of avalanche propagation, predominantly in the left-hemisphere subcortical–cortical and interhemispheric fronto-subcortical connections.

**Figure 3.**
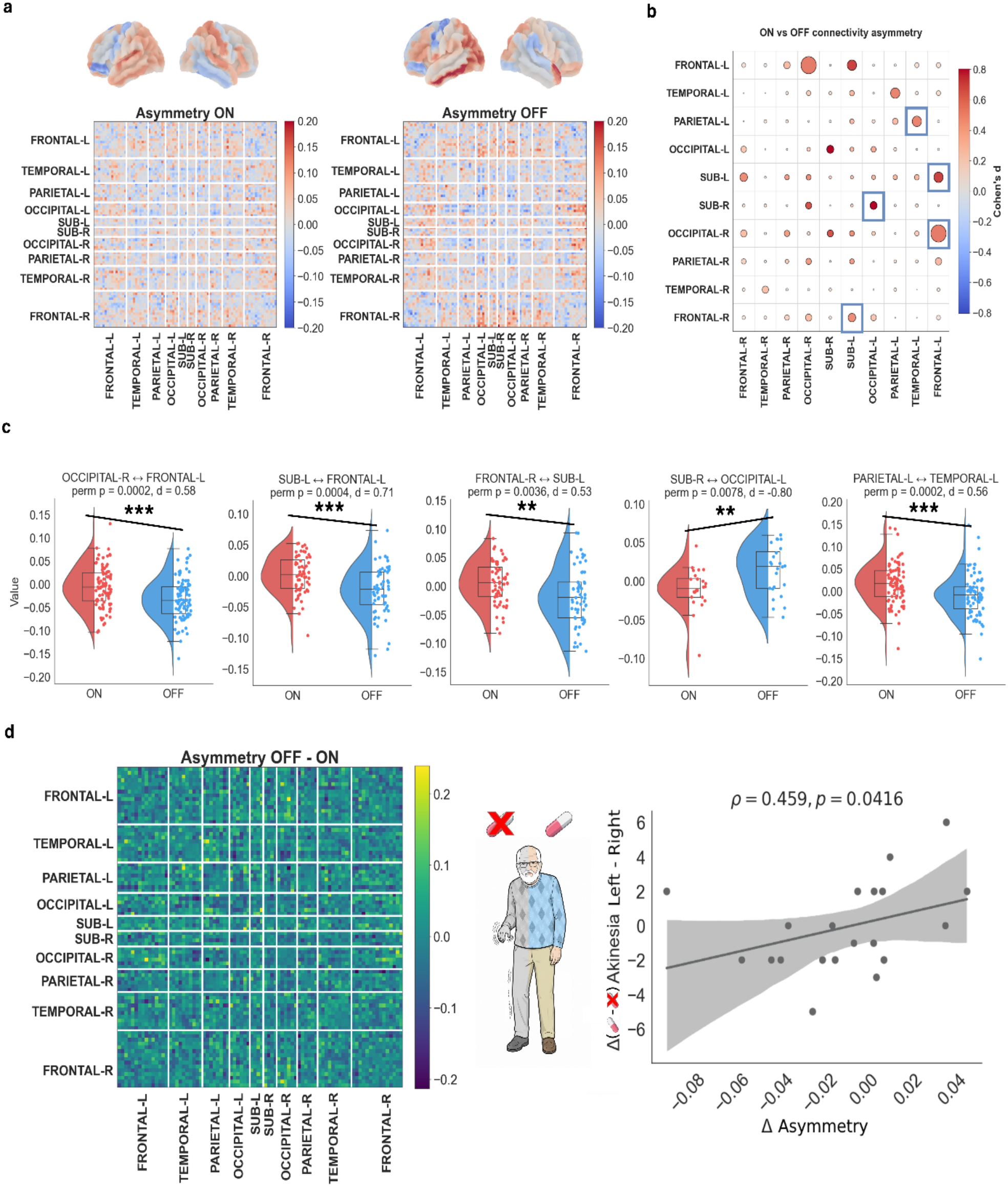
Medication-related alterations in network-level ATM asymmetry. **(a)** Group-average ATM asymmetry matrices for the ON and OFF conditions. **(b)** Summary plot of effect sizes (Cohen’s *d*) for all pairwise region connections, with connections surviving FDR correction highlighted. **(c)** Boxplots of the asymmetry distributions for the connections showing significant ON–OFF differences after FDR correction, with individual edge values (averaged across patients) shown. **(d)** Patient-averaged ON–OFF difference matrix of ATM asymmetry. The global asymmetry change encoded in this matrix is shown to predict, at the individual patient level, the medication-induced change in the laterality of akinetic symptoms (i.e., the ON–OFF difference in the right-minus-left akinesia score).

### Global asymmetry changes predict the medication effect on symptom laterality

Having established that medication induces systematic changes in the directionality of the spreading of neural avalanches across specific anatomical pathways, we asked whether these changes carried information about clinical outcomes at the individual level (Figure 3d). To assess whether overall ATM asymmetry could be related to medication-induced shifts in symptom laterality, we computed, for each patient, the global ON–OFF difference in ATM asymmetry and correlated it with the individual medication-induced change in akinesia laterality (right-left akinesia score difference, ON minus OFF). This correlation was statistically significant (Spearman’s *ρ* = 0.46, *p* = 0.041, *ρ_CV_ =* 0.08, *p_CV_* = 0.0004), indicating that the overall reconfiguration of interhemispheric asymmetry in resting-state avalanche dynamics is predictive of how much—and in what direction—dopaminergic therapy shifts the balance of akinetic symptoms between the two body sides. This finding motivated a more targeted investigation of the specific connections and hemispheric compartments driving the predictive relationship.

### Left-hemisphere intrahemispheric asymmetry predicts right-body medication response

The correlations between changes in intrahemispheric asymmetry metrics and medication-induced changes in unilateral akinesia scores were then assessed (Figure 4a–b). Across all intrahemispheric connections, the ON–OFF change in the asymmetry of the left occipital–left subcortical connection was the sole significant predictor of the medication-induced change in right-body akinesia (Spearman’s *ρ* = 0.75, *p* = 0.0001, *ρ_CV_ =* 0.29, *p_CV_* < 0.00001). Changes in left-hemisphere propagation asymmetry thus selectively predict the treatment response in the contralateral body side, consistent with the crossed organization of corticospinal projections. No ATM-derived metric predicted unilateral left akinesia scores.

**Figure 4.**
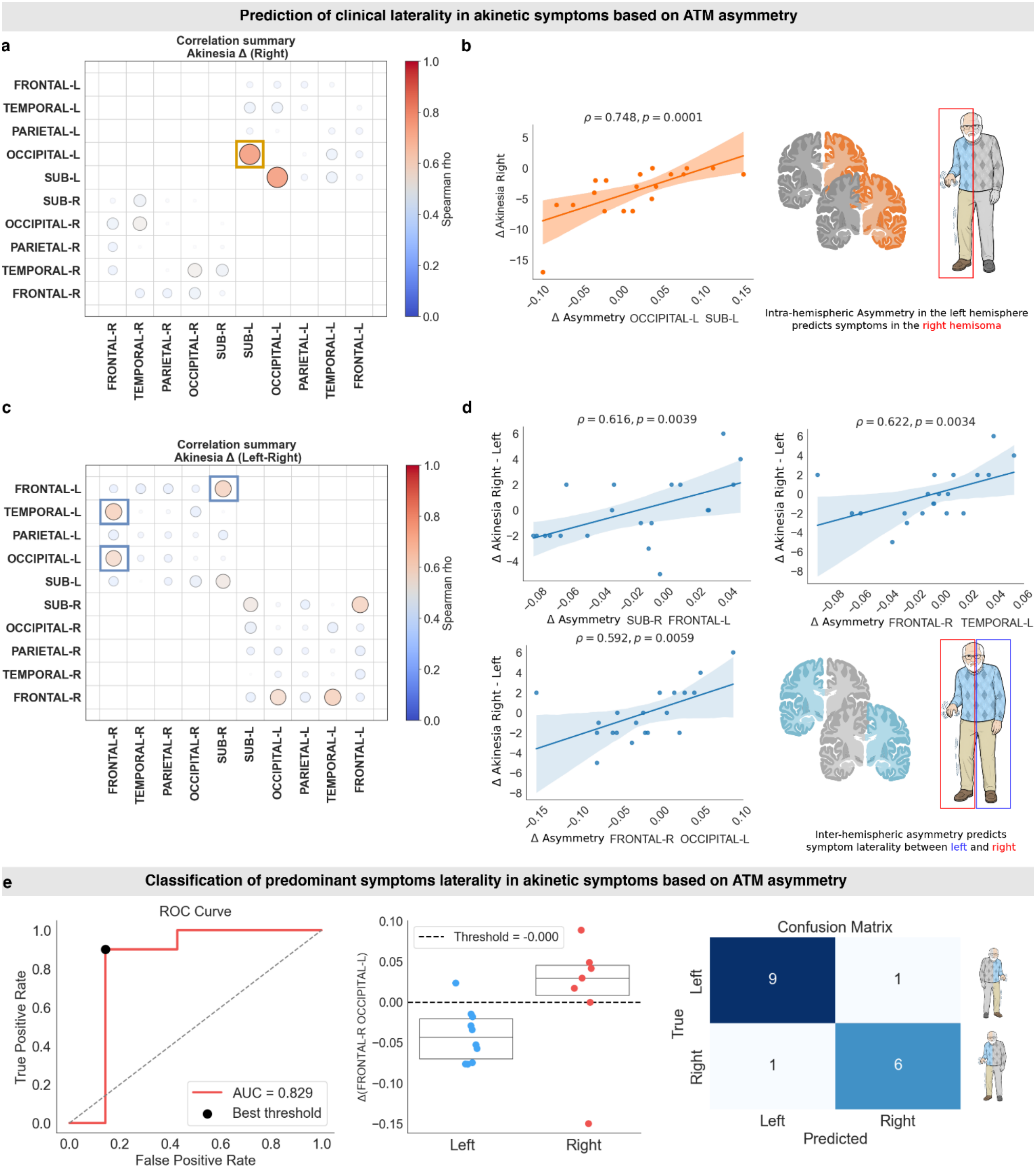
Associations between ATM asymmetry changes and clinical response to medication. **(a)** Correlation summary plot between medication-induced changes in intrahemispheric ATM asymmetry metrics and the medication-induced change in right-body akinesia, with relevant correlations highlighted. **(b)** Detail of the single significant association (left occipital–left subcortical connection). **(c)** Correlation summary plot between changes in interhemispheric ATM asymmetry metrics and the medication-induced change in the right-minus-left akinesia difference. The notation is the same as in (a). **(d)** Detail of the significant associations. Together, panels (a–d) show that left-hemisphere asymmetry changes predict the medication effect on right-body symptoms, while interhemispheric asymmetry changes predict the shift in overall akinesia laterality. **(e)** Classification analysis based on the most informative asymmetry metric (right frontal–left occipital interhemispheric connection), discriminating the direction of the medication-induced shift in symptom predominance. Results are shown as an ROC curve, distributions of the metric across patients shifting toward right- or left-body predominance, and the corresponding confusion matrix.

### Interhemispheric asymmetry changes predict the medication effect on symptom laterality

We next focused on interhemispheric connections and examined their relationship with the medication-induced change in akinesia laterality, quantified as the right-minus-left akinesia difference (Figure 4c–d). Three interhemispheric connections showed significant predictive associations with this clinical change. Specifically, the ON–OFF change in asymmetry between the left frontal and right subcortical regions was significantly correlated with the change in akinesia laterality (Spearman’s ρ = 0.62, p = 0.004; *ρ_CV_* = 0.22, *p_CV_* < 0.00001). Significant associations were also observed for the left temporal–right frontal connection (ρ = 0.62, p = 0.003; *ρ_CV_* = 0.37, *p_CV_* < 0.00001) and the left occipital–right frontal connection (ρ = 0.59, p = 0.006; *ρ_CV_* = 0.20, *p_CV_* < 0.00001).

### Classification of medication-induced symptom shift direction based on ATM asymmetry changes

Finally, we tested whether the single most predictive interhemispheric asymmetry metric (the ON–OFF change in the left occipital–right frontal connection asymmetry) could classify, at the individual level, the direction of the medication-induced correction in akinesia laterality (Figure 4e). Specifically, for each patient we asked whether medication moved the balance of akinetic symptoms toward greater right-body or greater left-body severity, irrespective of the pre-existing lateralization pattern. Of the 20 patients, 10 showed a shift toward left-body predominance (mean change: −2.2 ± 1.1) and 7 toward right-body predominance (mean change: 2.9 ± 1.5); the remaining 3 patients showed no directional shift and were excluded from the classification analysis. A sliding threshold approach was applied to the ON–OFF difference in the left occipital–right frontal asymmetry index: for each candidate threshold, patients were classified as shifting toward right- or left-body predominance depending on whether their metric value fell above or below it, and the threshold maximizing balanced accuracy was selected. This yielded an area under the curve (AUC) of 0.83 and a balanced accuracy of 88%, correctly identifying 9 out of 10 patients shifting toward left-body predominance and 6 out of 7 shifting toward right-body predominance. Crucially, the optimal threshold for the prediction of medication-induced laterality shift was 0.00, meaning that patients who showed a left- or right-shift in ATM propagation imbalance also experienced a same-direction shift in symptom imbalance after medication. This confirms that the medication-induced shift of directional imbalance in the ATM can capture the effects of medication on symptom laterality.

## Discussion

In this study, we investigated whether the directional organization of spontaneous neuronal-avalanche propagation is related to the lateralized clinical manifestations of Parkinson’s disease and their modulation by dopaminergic treatment. Importantly, we examined two distinct forms of imbalance. At the clinical level, laterality was defined as the difference in akinesia severity between the right and left sides of the body. At the physiological level, directional ATM asymmetry quantified the difference between directional propagation probabilities between pairs of brain regions. We then examined how these propagation biases were distributed across intra- and interhemispheric connections and whether their medication-induced reconfiguration tracked changes in clinical laterality. Our results show that dopaminergic medication modifies the directional organization of large-scale propagation and that these changes are associated with both unilateral motor improvement and shifts in symptom predominance across the two body sides.

The asymmetric onset and progression of Parkinson’s disease is one of its most characteristic clinical features^17,42^. Motor symptoms frequently emerge predominantly on one side of the body and often remain asymmetric throughout the disease course, reflecting the uneven degeneration of dopaminergic pathways across the two hemispheres^42^. Despite this, most neurophysiological studies do not explicitly account for hemispheric asymmetry. Our results suggest that spontaneous large-scale brain dynamics retain information about this lateralized organization and that such information can be captured by considering the directionality of activity propagation across brain regions.

One of the main findings of the present work is that dopaminergic medication was associated with a greater prevalence of significant ATM asymmetry across patients. Patients in the ON condition more frequently exhibited a significant directional bias in avalanche propagation than in the OFF condition. This observation suggests that dopaminergic treatment does not simply reduce motor impairment but is accompanied by a reorganization of large-scale spontaneous activity. Rather than promoting a more symmetric configuration of brain dynamics, medication appears to modify the balance of directional interactions across cortical and subcortical regions. Similar network-level effects of dopaminergic therapy have previously been reported using oscillatory and functional connectivity measures, which have shown that dopamine modulates large-scale communication patterns in Parkinson’s disease^43^. Our results extend these observations by showing that these effects are also evident in the temporal propagation patterns of neuronal avalanches.

The connection-level analyses further indicated that medication-related changes predominantly involved fronto-subcortical, occipito-subcortical and temporal–parietal interactions. Although the relatively small sample size does not allow strong conclusions regarding the specific neuroanatomical mechanisms underlying these effects, the recurrent involvement of frontal and subcortical regions is consistent with the well-established role of cortico-basal ganglia circuits in the pathophysiology of Parkinson’s disease. The observation that interhemispheric connections contributed to the prediction of symptom laterality further supports the idea that the clinical expression of Parkinson’s disease emerges from distributed network interactions rather than from isolated regional dysfunction^43–45^.

Changes in the topography of asymmetries of avalanche propagation were predictive of the lateralized clinical response to dopaminergic treatment. Intrahemispheric asymmetry changes within the left hemisphere predicted medication-induced improvements in contralateral akinesia, while interhemispheric asymmetry changes predicted shifts in overall symptom laterality. Moreover, a single asymmetry metric classified the direction of the medication-induced shift in symptom predominance with relatively high accuracy. These results indicate that the way spontaneous activity propagates across hemispheres carries clinically relevant information regarding individual treatment response.

Unlike conventional spectral or functional connectivity analyses, neuronal avalanches provide a description of the transient propagation of activity across brain networks. Avalanche Transition Matrices specifically characterize the probability that the activation of one region is followed by the activation of another, thereby capturing directional propagation patterns at the millisecond timescale. Recent studies have shown that ATM-derived measures are sensitive to disease-related alterations in several neurological disorders, including mild cognitive impairment^38^, amyotrophic lateral sclerosis^40^, Parkinson’s disease^41^ and epilepsy^46^.

Previous work^33^ demonstrated that levodopa modifies overall avalanche propagation within and between the motor cortex and STN and that these changes relate to global motor improvement. However, the ATMs used in that study were symmetrized to improve the reliability of the estimates. Consequently, reciprocal transition probabilities were collapsed into a single undirected measure, preventing the distinction between *i* → *j* and *j* → *i* propagations. Although that analysis captured medication-induced changes in overall propagation strength, it could not determine whether levodopa reorganized the direction of propagation, whether such reorganization differed across hemispheres, or whether it tracked changes in symptom laterality. The present study extends these findings by demonstrating that ATM asymmetry can be used to characterize the lateralized organization of spontaneous brain activity and its relationship with clinically relevant motor outcomes.

Our findings are consistent with those of Palmer et al.^47^, who showed that PD is characterized by altered effective connectivity across distributed cortical, subcortical, and interhemispheric networks during motor coordination, and that levodopa partially restores these connectivity patterns. The involvement of frontal–subcortical and interhemispheric pathways in our results supports this network-level account of dopaminergic action. Our study extends these observations by showing that levodopa-related reorganization is also detectable at rest in the directional propagation of fast, aperiodic activity and that it tracks individual changes in symptom laterality. Nevertheless, because our study did not include healthy controls, these medication-induced changes should be interpreted as network reconfiguration rather than normalization.

Several limitations of this study should be acknowledged. First, the cohort consisted of only twenty patients, which limits the statistical power of the analyses and warrants replication in larger datasets. Second, the present study focused exclusively on patients with Parkinson’s disease and therefore did not include a healthy control group for comparison. Finally, although ATM asymmetry captures directional propagation biases, it does not provide direct information regarding the underlying anatomical pathways responsible for these effects. Future studies combining structural connectivity measures and computational modelling may help to clarify the mechanisms linking dopaminergic degeneration, avalanche propagation and symptom laterality.

In conclusion, our results show that spontaneous neuronal avalanche propagation exhibits clinically relevant interhemispheric asymmetries in Parkinson’s disease and that dopaminergic medication systematically modulates these propagation patterns. Changes in ATM asymmetry predict the lateralized motor response to treatment, suggesting that the directional organization of resting-state brain dynamics provides useful information about individual differences in symptom expression and treatment effects. Explicitly accounting for hemispheric asymmetry may therefore improve the characterization of large-scale neural dynamics in Parkinson’s disease and contribute to the identification of novel neurophysiological markers of clinical variability.

## Methods

### Cohort description

Patients with early-stage Parkinson’s disease (PD) were consecutively enrolled at the Movement Disorders Unit, First Division of Neurology, University of Campania “Luigi Vanvitelli” (Naples, Italy). Diagnosis was established in accordance with the UK Parkinson’s Disease Society Brain Bank diagnostic criteria. Inclusion criteria required disease onset after 40 years of age, to exclude early-onset parkinsonism, and a modified Hoehn and Yahr (H&Y) stage not exceeding 4. Exclusion criteria included a diagnosis of Parkinson’s disease–associated dementia, clinically relevant cognitive impairment as indicated by an age- and education-adjusted Montreal Cognitive Assessment (MoCA)^48^ score at or below the validated Italian cutoff, as well as the presence of other neurological disorders or unstable medical conditions. Disease severity was assessed using the Hoehn and Yahr staging system and the motor subsection (Part III) of the Unified Parkinson’s Disease Rating Scale (UPDRS)^49^. Motor evaluations were performed in the OFF-medication state following overnight withdrawal of dopaminergic treatment. The levodopa equivalent daily dose (LEDD) was calculated separately for dopamine agonists alone (LEDD-DA) and for the combined dopamine agonist plus levodopa regimen (total LEDD). Global cognitive function was evaluated using the Montreal Cognitive Assessment, which consists of 12 subtasks probing multiple cognitive domains, including delayed verbal memory recall, visuospatial abilities, and executive functions. All participants were right-handed. Written informed consent was obtained from all participants prior to enrollment. The study protocol was approved by the local Ethics Committee of the University of Naples “L. Vanvitelli” and was conducted in accordance with the principles of the Declaration of Helsinki.

### MEG acquisition

Magnetoencephalographic (MEG) recordings were obtained using a whole-head system comprising 163 magnetometers and 9 reference sensors, housed within a magnetically shielded room (AtB Biomag UG, Ulm, Germany). Prior to data acquisition, the spatial positions of four head position indicator coils and four anatomical landmarks (nasion, left and right pre-auricular points, and vertex) were digitized using a Polhemus Fastrak system. MEG signals were collected during two resting-state sessions of 2.5 minutes each, with participants instructed to keep their eyes closed, remain relaxed, and refrain from engaging in structured thought. All recordings were performed both in the OFF-and in the ON-medication condition. Task instructions were communicated immediately before each session via an intercom system. Head position was monitored at the beginning of each recording segment. Following anti-aliasing filtering, data were sampled at 1024 Hz. Offline preprocessing included application of a fourth-order Butterworth infinite impulse response (IIR) band-pass filter to retain frequencies between 0.5 and 48 Hz. All filtering procedures were implemented using custom MATLAB scripts within the FieldTrip toolbox (using the 2014 version)^50^. Simultaneous electrocardiogram (ECG) and electrooculogram (EOG) signals were also recorded to facilitate artifact correction.

### MRI acquisition

Structural magnetic resonance imaging (MRI) data were acquired using a 3 T scanner equipped with an 8-channel phased-array head coil (General Electric Healthcare, Milwaukee, WI, USA). MRI scans were obtained either following the MEG session or within a time window ranging from 21 days to one month prior to MEG acquisition. High-resolution three-dimensional T1-weighted images were collected using an inversion-recovery prepared fast spoiled gradient-recalled echo sequence (repetition time = 6988 ms, inversion time = 1100 ms, echo time = 3.9 ms, flip angle = 10°, voxel resolution = 1 × 1 × 1.2 mm³).

### Preprocessing

Environmental magnetic noise was attenuated by means of principal component analysis (PCA). Specifically, reference sensor signals were orthogonalized to construct a noise subspace, onto which the brain sensor signals were projected. The resulting projections were subsequently removed to obtain denoised MEG signals. This procedure was implemented using the PCA-based filtering routines available in the FieldTrip toolbox. Segments contaminated by excessive noise were identified through visual inspection of the entire dataset by an experienced rater. On average, 130±2 channels were retained for further analysis. Independent component analysis (ICA) was subsequently applied to remove physiological artifacts, including cardiac activity (typically 1–2 components) and ocular artifacts (0–1 components), from the MEG recordings.

### Avalanche Transition Matrices computation

To characterize large-scale brain dynamics, neuronal avalanches were extracted from the source-reconstructed regional time series. For each participant, signals from all regions of interest (ROIs) were z-score normalized. Following the approach proposed in Scarpetta et al.^51^, suprathreshold events were identified by examining the deviation of the empirical distribution of the normalized signals from a Gaussian distribution. Based on this analysis, a threshold of 3 standard deviations (|σ| > 3) was selected and consistently applied across participants to identify significant regional activations. The empirical signal distributions and their comparison with the corresponding Gaussian distributions are reported in Supplementary Figure 1a,b.

The activity of each ROI was subsequently binarized according to this threshold. We considered a time point active when at least one ROI exhibited a suprathreshold event. Neuronal avalanches were defined as sequences of at least two consecutive active time points, with each time point corresponding to a sampling interval of 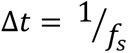, where *f_s_* is the sampling frequency. An avalanche started at the first time point containing at least one suprathreshold activation and terminated when no ROI remained active. Avalanche duration was defined as the number of consecutive active time bins, whereas avalanche size was defined as the total number of suprathreshold regional activations occurring throughout the avalanche.

To further characterize the detected events and assess their consistency with avalanche-like dynamics, the empirical distributions of avalanche size and duration were examined across participants. These distributions are reported in Supplementary Figure 1c,d, together with the suprathreshold-event distributions used for threshold selection.

To characterize the spatiotemporal propagation of activity, Avalanche Transition Matrices (ATMs) were computed from the detected neuronal avalanches. Only avalanches lasting at least two temporal bins were included in the ATM computation; single-bin avalanches were excluded because they do not contain consecutive time points and therefore cannot provide information about temporal transitions between ROIs.

To characterize the spatiotemporal propagation of neuronal activity, Avalanche Transition Matrices were computed for each avalanche that lasted at least two different time bins. Each matrix element *T*(*i*, *j*) represented the conditional probability that ROI *j* became active at time *t* + Δ*t*, given that ROI *i* was active at time *t*, where *Δt* corresponded to one temporal bin (approximately 1 ms for a bin size of one sample). Avalanche-specific ATMs were first computed independently, then averaged across avalanches to obtain a participant-specific matrix. The antisymmetric component of each subject’s ATM was computed as:

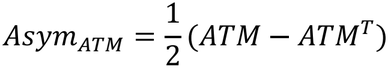

By construction, *Asym_ATM_* captures the net directional bias in avalanche propagation between each pair of brain regions, with positive entries indicating predominant propagation from region *i* to region *j* and negative entries indicating the reverse. Importantly, this antisymmetric component quantifies directional propagation imbalance rather than hemispheric laterality. For any pair of regions, it represents the difference between the probabilities of propagation in the two reciprocal directions. Our hypothesis was that the directional propagation imbalance between brain regions in opposite hemispheres (i.e., the average *Asym_ATM_* values in the subset of [*i*, *j*] indices such that *i* pertains to the left hemisphere and *j* to the right hemisphere) could encode information about hemispheric PD symptom laterality and its medication-induced changes.

Regional asymmetry indices were then computed by parcellating brain regions into five lobar and subcortical groups (Frontal, Temporal, Parietal, Occipital, and Subcortical) according to the AAL atlas^52^. The Frontal group comprised the precentral gyrus, superior, middle, and inferior frontal gyri (including orbital parts), rolandic operculum, supplementary motor area, olfactory cortex, medial frontal regions, rectus gyrus, and anterior cingulate. The Temporal group included the hippocampus, parahippocampal gyrus, amygdala, fusiform gyrus, Heschl’s gyrus, superior, middle, and inferior temporal gyri, and the temporal poles. The Parietal group comprised the postcentral gyrus, superior and inferior parietal lobules, supramarginal and angular gyri, precuneus, and paracentral lobule. The Occipital group included the calcarine sulcus, cuneus, lingual gyrus, and superior, middle, and inferior occipital gyri. The Subcortical group comprised the caudate nucleus, putamen, pallidum, and thalamus. All groupings were defined bilaterally, yielding ten regional compartments (five per hemisphere).

For each pair of regional compartments, either within a single hemisphere (intrahemispheric) or across hemispheres (interhemispheric), the corresponding regional asymmetry index was defined as the mean value of the asymmetric ATM entries belonging to the submatrix indexed by the two compartments. This yielded a set of scalar asymmetry indices summarizing the directional propagation bias between each pair of lobar or subcortical areas.

### Prediction of clinical laterality

The ability of individual asymmetry indices to predict the direction of the medication-induced shift in akinesia laterality was assessed using a sliding threshold classification approach. For each patient, the medication effect on laterality was defined as the ON–OFF difference in the right-minus-left composite akinesia score, as:

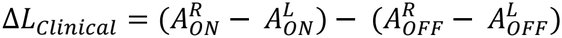

where 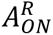 and 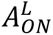 denote right- and left-body akinesia scores in the medicated condition, respectively (similarly, 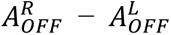 denote the lateralized akinesia scores in the unmedicated condition). Patients were labeled as shifting toward right-body predominance if this difference was positive, and toward left-body predominance if negative; the three patients showing no directional shift were excluded from this analysis. The adopted definition of clinical laterality preserves hemispheric directionality (following a right-minus-left convention). This was done to correlate this laterality score with *Asym_ATM_*, measuring directional bias in neural activity propagation.

For a given asymmetry metric, classification was performed by sweeping a threshold across the range of observed values and, at each threshold, assigning labels based on whether individual values fell above or below it. A receiver operating characteristic (ROC) curve was constructed by computing the true positive rate and false positive rate across all thresholds, treating the shift-toward-left group as the positive class. The AUC was used as the primary summary measure of discriminability. The optimal classification threshold was selected as the value maximizing overall balanced accuracy across the sweep, and the resulting confusion matrix was computed to report per-class correct identification rates.

### Statistical analysis

To assess whether individual patients exhibited a systematic directional asymmetry in avalanche propagation (that is, a net predominance of propagation in one interhemispheric direction over the other), a two-sided Wilcoxon signed-rank test against a zero median was applied to each patient’s asymmetry matrix, separately for the ON and OFF conditions. Laterality was determined for p < 0.05 after Bonferroni correction. A binomial test was then used to assess whether in each condition there was a significant predominance of lateralized patients.

Group-level differences between ON and OFF conditions in regional asymmetry indices and in symptom laterality scores were assessed using paired t-tests across the 20 patients.

Connection-level ON–OFF differences were tested using non-parametric Mann–Whitney U-tests, supplemented by permutation-based p-values computed from 10,000 random permutations of the condition labels. Effect sizes were quantified using Cohen’s *d*. Multiple comparison correction was applied across all tested connections using the Benjamini–Hochberg false discovery rate (FDR) procedure, as implemented in the *statsmodels* library; only connections with *p*_FDR < 0.05 are reported.

The relationship between ON–OFF changes in ATM asymmetry metrics and medication-induced changes in clinical laterality was assessed using Spearman rank correlation with leave-one-out cross-validation (LOOCV): at each fold, the correlation was estimated on *N* − 1 subjects and the predicted value for the held-out subject was obtained from the fitted relationship; the reported correlation coefficient reflects the average across folds. Intrahemispheric asymmetry metrics, indexing propagation asymmetry within a single hemisphere, were tested against unilateral akinesia changes (right-body and left-body scores separately), while interhemispheric metrics were tested against the bilateral laterality difference (right-minus-left akinesia change). In all cases, the predictor variable was defined as the ON–OFF difference in the asymmetry metric, to capture the medication-induced reconfiguration of avalanche propagation directionality rather than its absolute level in either condition.

## Code availability

The code used for avalanche detection and ATM computation is released as part of the pyAvalanches python package^53^ and is available at, [https://github.com/morgane-marz/pyAvalanches]. The code used for the analysis is available from the corresponding author upon reasonable request.

## Data availability

The data that support the findings of this study are available from the corresponding author upon reasonable request to the corresponding author, subject to approval by the local Ethics Committee and to privacy regulations protecting patient data.

## Acknowledgements

This work was supported by the EBRAINS-Italy “nodo italiano” grant (CUP B51E22000150006); by the European Union’s Horizon Europe research and innovation programme under grant agreements No. 101147319 (EBRAINS 2.0) and No. 101137289 (Virtual Brain Twin); and by the French National Research Agency (ANR) under grant ANR-22-PESN-0012 (France 2030 programme). LGA and AM were supported by #NEXTGENERATIONEU (NGEU) and funded by the Ministry of University and Research (MUR), National Recovery and Resilience Plan (NRRP), project EBRAINS-Italy (IR0000011) – European Brain ReseArch INfrastructureS-Italy (DN. 101 16.06.2022), and project MNESYS (PE0000006) – A Multiscale integrated approach to the study of the nervous system in health and disease (DN. 1553 11.10.2022). The funders had no role in study design, data collection and analysis, decision to publish, or preparation of the manuscript.

## Author contributions

L.G.A., M.A. and P.S. conceived the study and wrote the manuscript; L.G.A. performed the analysis, E.G., M.d.L. and E.T.L. acquired the data; G.C., M.D. and D.D. contributed to the analysis; A.M. and P.S. supervised the work. All authors reviewed and approved the final manuscript.

## Competing interests

The authors declare no competing interests.

## Notes

### Competing Interest Statement

The authors have declared no competing interest.

### Author Declarations

The study protocol was approved by the local Ethics Committee of the University of Campania "Luigi Vanvitelli" (Naples, Italy)

