## Supplementary Materials for "Aperiodic neural activity predicts the effect of dopaminergic medication on Parkinson’s disease symptom laterality"

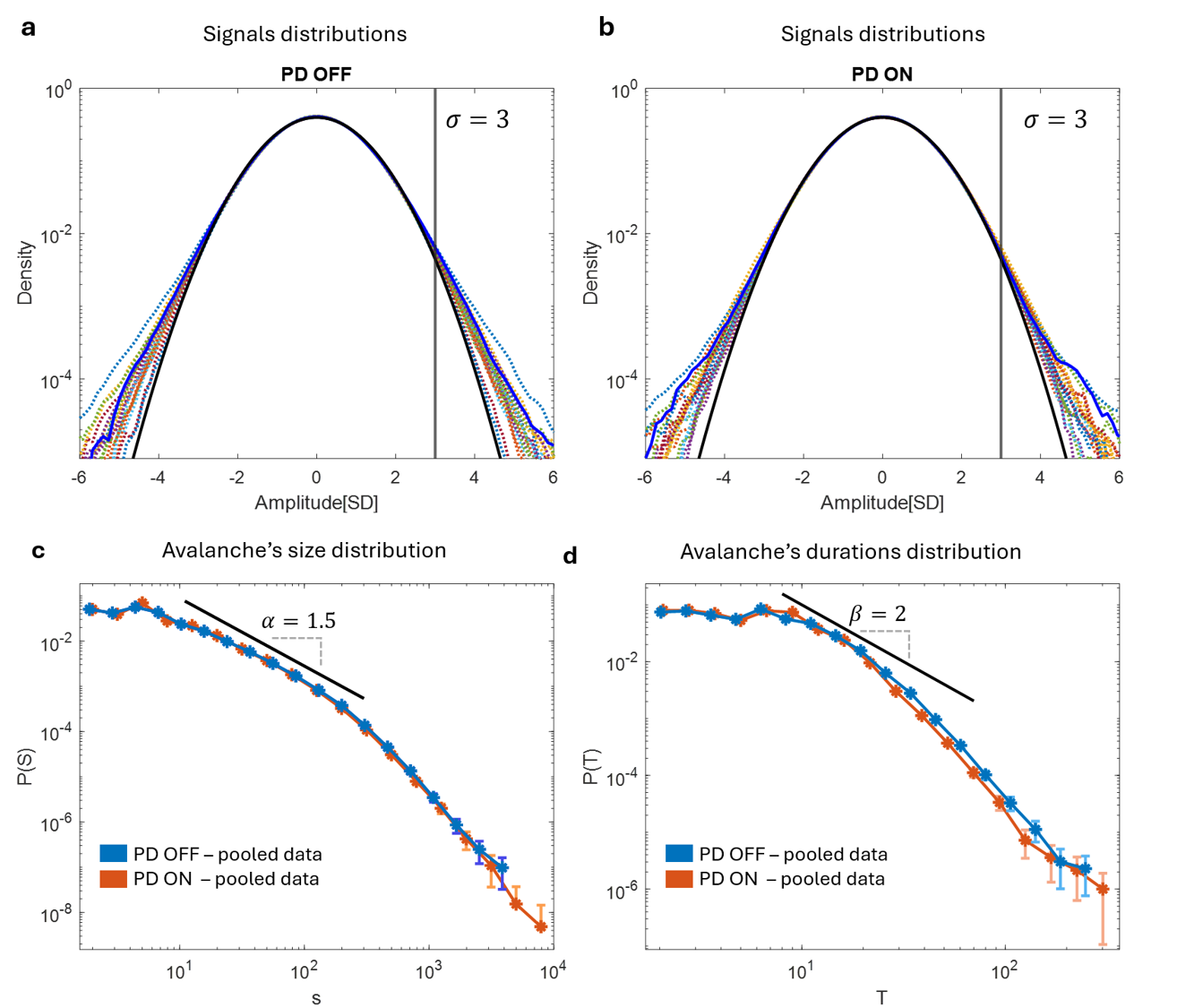

**Supplementary Figure 1. Threshold selection and distributions of neuronal avalanche size and duration in PD OFF and PD ON conditions. (a, b)** Empirical distributions of the *z*-scored regional activity for individual participants (colored dotted curves) in the PD OFF (left) and PD ON (right) conditions. The blue curve represents the theoretical Gaussian distribution expected after *z*-scoring, whereas the black curve represents the empirical mean distribution across participants. The vertical gray line indicates the threshold (3σ) used to identify suprathreshold events. The departure of the empirical distributions from the Gaussian behavior in the tails illustrates the presence of large-amplitude events beyond those expected from a Gaussian process. **(c)** Distribution of avalanche sizes, P(s), pooled across participants, for the PD OFF (blue) and PD ON (dark orange) conditions and displayed on logarithmic axes. Both conditions show a broad distribution characterized by an approximately linear regime in log–log coordinates, consistent with a power-law-like behavior. The black line indicates, for visual reference, the theoretical scaling P(s) ∝ s^−α^, with α = 1.5, expected for a critical branching process and for the healthy state. The line is not a fit to the empirical data and is included only as a reference for the expected theoretical scaling. (d) Distribution of avalanche durations, P(T), pooled across participants, for the PD OFF (blue) and PD ON (dark orange) conditions. As for avalanche size, the distributions exhibit an approximately linear regime in log–log coordinates, consistent with a power-law-like behavior. The black line indicates the theoretical scaling P(T) ∝ T^−β^, with β = 2, expected for a critical branching process, and is shown for visual reference rather than as a fit to the data. The empirical distributions show deviations from the ideal theoretical slopes, as expected in finite experimental data and potentially reflecting differences from the idealized branching-process dynamics. Error bars represent twice the estimated standard deviation of the empirical probability in each bin, assuming binomial counting statistics.

| S | FM | NR | rAR | lAR | rLR | lLR | rFi | lFi | rH | lH | rPH | lPH | rFo | lFo | rLA | lLA | UPDRS |
| --- | --- | --- | --- | --- | --- | --- | --- | --- | --- | --- | --- | --- | --- | --- | --- | --- | --- |
| 0 | 0 | 0 | 1 | 1 | 1 | 1 | 1 | 1 | 0 | 0 | 0 | 0 | 0 | 1 | 0 | 1 | 9 |
| 0 | 0 | 0 | 3 | 2 | 3 | 2 | 1 | 2 | 1 | 2 | 2 | 2 | 2 | 2 | 2 | 2 | 37 |
| 0 | 0 | 0 | 1 | 0 | 1 | 1 | 1 | 0 | 1 | 1 | 1 | 1 | 1 | 1 | 0 | 0 | 13 |
| 0 | 0 | 0 | 0 | 1 | 1 | 1 | 1 | 0 | 1 | 0 | 0 | 0 | 1 | 0 | 1 | 0 | 12 |
| 2 | 1 | 1 | 0 | 1 | 0 | 1 | 1 | 1 | 1 | 2 | 1 | 1 | 1 | 2 | 1 | 1 | 25 |
| 2 | 2 | 0 | 0 | 0 | 0 | 0 | 2 | 1 | 2 | 1 | 2 | 1 | 2 | 1 | 1 | 3 | 33 |
| 1 | 1 | 0 | 1 | 2 | 1 | 2 | 1 | 2 | 1 | 2 | 1 | 2 | 1 | 2 | 1 | 2 | 28 |
| 0 | 2 | 3 | 2 | 2 | 1 | 1 | 1 | 1 | 1 | 1 | 1 | 1 | 0 | 0 | 0 | 0 | 21 |
| 1 | 2 | 1 | 3 | 2 | 3 | 2 | 2 | 2 | 2 | 2 | 2 | 1 | 3 | 2 | 3 | 2 | 46 |
| 2 | 2 | 0 | 1 | 1 | 2 | 2 | 1 | 1 | 1 | 1 | 2 | 2 | 1 | 2 | 1 | 2 | 33 |
| 1 | 2 | 0 | 1 | 2 | 1 | 2 | 2 | 2 | 1 | 1 | 1 | 1 | 1 | 2 | 1 | 2 | 32 |
| 1 | 2 | 0 | 0 | 1 | 0 | 1 | 0 | 0 | 0 | 0 | 0 | 1 | 1 | 1 | 0 | 0 | 10 |
| 2 | 2 | 1 | 1 | 0 | 1 | 0 | 2 | 3 | 3 | 2 | 2 | 3 | 3 | 2 | 3 | 2 | 44 |
| 0 | 2 | 0 | 1 | 1 | 2 | 2 | 2 | 1 | 2 | 1 | 2 | 2 | 2 | 1 | 2 | 1 | 34 |
| 0 | 1 | 0 | 1 | 2 | 1 | 3 | 0 | 1 | 0 | 1 | 0 | 1 | 0 | 1 | 0 | 1 | 19 |
| 3 | 2 | 3 | 2 | 3 | 4 | 3 | 4 | 3 | 4 | 4 | 4 | 4 | 4 | 3 | 3 | 3 | 73 |
| 0 | 0 | 0 | 1 | 0 | 1 | 0 | 1 | 1 | 0 | 0 | 0 | 1 | 0 | 1 | 1 | 1 | 9 |
| 2 | 2 | 1 | 2 | 1 | 1 | 1 | 1 | 2 | 2 | 1 | 2 | 2 | 2 | 1 | 1 | 1 | 33 |
| 1 | 2 | 0 | 1 | 1 | 1 | 0 | 3 | 2 | 2 | 2 | 2 | 2 | 2 | 2 | 1 | 1 | 34 |
| 2 | 2 | 0 | 1 | 2 | 1 | 2 | 1 | 2 | 1 | 2 | 1 | 2 | 1 | 2 | 1 | 2 | 37 |

**Supplementary Table 1. Motor scores** of enrolled patients (represented by different rows) in the OFF-medication condition. Abbreviations: S: speech, FM: facial mimicry, NR: neck rigidity, AR: arm rigidity, LR: leg rigidity, Fi: finger movement, H: hand movement, PH: pronation–supination of the hand, Fo: foot movement, LA: leg agility, UPDRS: total UPDRS-III score. The prefixes “r” and “l” stand for right and left, respectively.

| S | FM | NR | rAR | lAR | rLR | lLR | rFi | lFi | rH | lH | rPH | lPH | rFo | lFo | rLA | lLA | UPDRS |
| --- | --- | --- | --- | --- | --- | --- | --- | --- | --- | --- | --- | --- | --- | --- | --- | --- | --- |
| 0 | 0 | 0 | 0 | 1 | 0 | 1 | 0 | 0 | 0 | 0 | 0 | 0 | 0 | 1 | 0 | 1 | 4 |
| 0 | 0 | 0 | 1 | 1 | 1 | 1 | 1 | 1 | 1 | 1 | 1 | 1 | 2 | 2 | 2 | 2 | 26 |
| 0 | 0 | 0 | 0 | 0 | 0 | 0 | 0 | 0 | 0 | 0 | 0 | 0 | 0 | 0 | 0 | 0 | 2 |
| 0 | 0 | 0 | 0 | 1 | 1 | 1 | 0 | 0 | 0 | 0 | 0 | 0 | 1 | 0 | 1 | 0 | 8 |
| 1 | 1 | 1 | 0 | 1 | 0 | 1 | 1 | 1 | 1 | 1 | 1 | 1 | 1 | 1 | 1 | 1 | 20 |
| 1 | 1 | 0 | 0 | 0 | 0 | 0 | 0 | 0 | 1 | 1 | 1 | 1 | 0 | 0 | 0 | 0 | 15 |
| 0 | 0 | 0 | 1 | 2 | 0 | 0 | 1 | 1 | 1 | 1 | 1 | 1 | 1 | 1 | 1 | 1 | 18 |
| 0 | 1 | 2 | 1 | 1 | 0 | 0 | 0 | 0 | 1 | 1 | 0 | 0 | 0 | 0 | 0 | 0 | 10 |
| 1 | 1 | 1 | 2 | 1 | 2 | 1 | 1 | 1 | 1 | 1 | 1 | 1 | 2 | 1 | 2 | 1 | 29 |
| 1 | 1 | 0 | 1 | 1 | 2 | 2 | 1 | 1 | 1 | 1 | 1 | 1 | 1 | 1 | 1 | 1 | 26 |
| 1 | 1 | 0 | 0 | 1 | 0 | 1 | 1 | 1 | 1 | 1 | 1 | 1 | 1 | 1 | 1 | 1 | 20 |
| 0 | 1 | 0 | 1 | 1 | 0 | 0 | 0 | 0 | 0 | 0 | 0 | 0 | 0 | 1 | 0 | 0 | 4 |
| 2 | 2 | 0 | 0 | 0 | 0 | 0 | 2 | 3 | 3 | 2 | 2 | 2 | 3 | 2 | 3 | 2 | 39 |
| 0 | 1 | 0 | 0 | 1 | 1 | 1 | 1 | 1 | 1 | 1 | 1 | 1 | 1 | 1 | 1 | 1 | 20 |
| 0 | 0 | 0 | 1 | 1 | 1 | 2 | 0 | 1 | 0 | 1 | 0 | 1 | 0 | 1 | 0 | 1 | 15 |
| 2 | 2 | 1 | 1 | 1 | 1 | 1 | 1 | 1 | 1 | 1 | 1 | 1 | 1 | 1 | 2 | 2 | 26 |
| 0 | 0 | 0 | 1 | 0 | 1 | 0 | 0 | 0 | 0 | 0 | 0 | 1 | 0 | 1 | 1 | 1 | 7 |
| 1 | 1 | 1 | 1 | 1 | 1 | 1 | 1 | 1 | 1 | 1 | 1 | 1 | 1 | 1 | 1 | 1 | 22 |
| 1 | 1 | 0 | 1 | 0 | 1 | 0 | 1 | 1 | 1 | 2 | 1 | 2 | 1 | 2 | 0 | 0 | 18 |
| 2 | 2 | 0 | 0 | 1 | 1 | 2 | 1 | 1 | 1 | 1 | 1 | 2 | 1 | 1 | 1 | 1 | 27 |

**Supplementary Table 2. Motor scores** of enrolled patients (represented by different rows) in the ON-medication condition. Abbreviations: S: speech, FM: facial mimicry, NR: neck rigidity, AR: arm rigidity, LR: leg rigidity, Fi: finger movement, H: hand movement, PH: pronation–supination of the hand, Fo: foot movement, LA: leg agility, UPDRS: total UPDRS-III score. The prefixes “r” and “l” stand for right and left, respectively.
